# Effects of Exercise Familiarization Sessions and Fasting on Plasma Clinical Analytes in the MoTrPAC Pre-COVID Phase

**DOI:** 10.64898/2026.12.10.26369877

**Authors:** Leanna M. Ross, Courtney G. Simmons, Michael J. Muehlbauer, Danhong Lu, Nicolas Musi, Christopher B. Newgard, William E. Kraus, Michael E. Miller, Byron C. Jaeger, the MoTrPAC Study Group

**Affiliations:** Duke Molecular Physiology Institute, Duke University School of Medicine, Durham, NC, USA; Division of Cardiology, Department of Medicine, Duke University School of Medicine, Durham, NC, USA; Department of Biostatistics and Data Science, Wake Forest University School of Medicine, Winston-Salem, NC, USA; Division of Public Health Sciences, Wake Forest University School of Medicine, Winston-Salem, NC, USA; Department of Medicine, Cedars-Sinai Medical Center, Los Angeles, CA, USA; Department of Pharmacology and Cancer Biology, Duke University School of Medicine, Durham, NC, USA; Division of Endocrinology, Nutrition and Metabolism, Department of Medicine, Duke University School of Medicine, Durham, NC, USA

## Abstract

**Background and Purpose:** Before COVID-19 suspended recruitment for the Molecular Transducers of Physical Activity Consortium (MoTrPAC), 175 sedentary adults were randomized to control, endurance exercise (EE), or resistance exercise (RE). Before baseline testing, EE and RE participants completed exercise familiarization sessions followed by a 5-8 day washout (median: 6 days). We explored whether exercise familiarization sessions and the extended fasting period influenced plasma clinical analyte concentrations before and during the acute exercise test.

**Methods:** After an overnight fast, participants completed a baseline acute exercise bout or rest period, before, during, and after which we measured nine circulating metabolites and peptides (“clinical analytes”): glucose, lactate, creatine kinase, glycerol, total ketones, non-esterified fatty acids (NEFA), insulin, glucagon, and cortisol. Participants were randomized to post-exercise sampling profiles, each contributing a subset of timepoints. We used linear mixed models, adjusted for sex and body mass index, to account for repeated measurements across sampling profiles.

**Results:** Pre-exercise concentrations of lactate, glycerol, glucagon, and creatine kinase differed among groups, particularly in the RE group, consistent with residual effects of familiarization. In the control group, glucose and insulin concentrations decreased and glycerol, ketone, and NEFA concentrations increased by 3.5 h, consistent with the 14- to 16-h fasting period.

**Conclusions:** Exercise familiarization and the timing of fasting can shape baseline metabolic responses and interpretation of exercise outcomes. A time-matched non-exercise control group, analyzed with models accommodating sampling profiles, accounts for both effects. These results provide insight for future MoTrPAC studies, which will validate these findings in a larger participant pool.

## INTRODUCTION

In 2016, the National Institutes of Health (NIH) Common Fund launched the Molecular Transducers of Physical Activity Consortium (MoTrPAC), the first large mechanistic trial to generate a comprehensive molecular map of acute and chronic responses to exercise (1, 2). The overarching goal of the study is to better understand the integrated physiology underlying exercise-induced health benefits (3). To accomplish this goal, MoTrPAC employs a complex, multi-component integrative study design that includes familiarization exercise sessions prior to baseline data collection. The purpose of the current analysis was to explore whether these pre-exercise training exposures and other unanticipated confounders of the study design might impact the interpretation of exercise-induced effects on physiologic responses.

Prior to MoTrPAC’s suspension due to COVID-19, 175 adult sedentary, randomized participants completed a baseline acute exercise bout or control rest period (4). At multiple timepoints during and after the acute bout, plasma samples were analyzed for concentrations of nine plasma clinical analytes, including metabolites, hormones, and other circulating peptides. We sought to determine if the washout period following the exercise familiarization sessions was sufficiently timed to allow these clinical analytes to return to normal baseline levels by the start of the acute bout test. To test this hypothesis, we examined differences in concentrations for each analyte among randomized groups at the pre-exercise timepoint. A secondary objective was to evaluate whether analyte concentrations were stable in the control (no exercise) group before, during and after the designated rest period. To test this hypothesis, we examined analyte concentrations in the control group throughout the temporal sampling period.

## MATERIALS AND METHODS

The clinical portion of MoTrPAC includes both adult and pediatric components, and the study design and protocol for these components have been published (3). The study was conducted in accordance with the Declaration of Helsinki and approved by the Institutional Review Board of Johns Hopkins University School of Medicine (IRB protocol # JHMIRB5; approval date: 05/06/2019). All participants provided written informed consent for the MoTrPAC study. All analyses and results are shared in compliance with the NIH Genomic Data Sharing (GDS) policy and Data and Safety Monitoring Board requirements. Specific datasets used in the preparation of this article are listed in the data availability statement.

As part of the adult component of MoTrPAC (NCT03960827), sedentary participants were randomized to 12 weeks of control (no exercise), endurance exercise (EE) training, or resistance exercise (RE) training. Before and after the 12-week training period, participants completed an acute EE session, RE session, or rest period corresponding to their randomization group, during which blood, skeletal muscle, and adipose biospecimens were collected to allow for examination of acute molecular responses (*i.e.,* acute tests). For these acute tests, participants were also randomized to specified timepoints for post-exercise biospecimen collections (see *Blood Samples* below) (3).

### Familiarization sessions

Leading up to the acute tests, the EE and RE groups underwent 2 (EE) or 3 (RE) familiarization sessions for their exercise mode-specific testing procedures, followed by a 5-8 day washout after the last familiarization session prior to the baseline acute test. All familiarization sessions were intended to be separated by at least two days. The EE sessions were designed to establish the workload on the cycle ergometer that elicits approximately 65% of a participant’s peak V̇O_2_. Beginning with a 5-min warm-up on a stationary cycle performed at 50-60% of the heart rate reserve, the RE sessions were designed to establish resistance levels required for each of the 8 exercises of the acute exercise test that would elicit fatigue within 8-12 repetitions in each of 3 sets.

### Acute test

On the day of an acute exercise test or control rest, participants arrived in an overnight fasted state and rested for 30 min prior to pre-exercise (or pre-rest for control) biospecimen (blood, skeletal muscle, and adipose) collection. Participants then performed a standardized acute exercise session (or rest for controls) and underwent biospecimen collections. EE participants completed a 45-min EE session, which included a 5-min warm-up completed at 50% of the power output estimated to elicit 65% peak V̇O_2_ followed by 40-min at the power estimated to elicit 65% peak V̇O_2_. Participants completed a 1-min cool-down at approximately 25W before post-exercise biospecimen collections. RE participants completed a 5-min warm-up on a treadmill or cycle performed at 50-60% of the heart rate reserve (established from a cardiopulmonary exercise test) followed by an RE session. The RE session consisted of the following exercises: chest press, overhead press, seated row, triceps extension, biceps curl, leg press, leg curl, and leg extension. Three sets of each exercise were performed to volitional muscular fatigue, with a 90-s rest between each exercise and each set. The initial resistance for each exercise to elicit 8-12 repetitions was determined from the second familiarization session, and the resistance from set-to-set was reset depending on the response to target fatigue within 8-12 repetitions for the subsequent set. Specifically for the chest press, seated row, and leg press exercises, participants performed a warm-up set of 10 repetitions at 70% of the targeted resistance, followed by 60-s of rest. Following the RE session, participants proceeded to the post-exercise biospecimen collections. Control participants completed biospecimen collections without performing an exercise session during the acute tests.

Participants were instructed to refrain from cyclooxygenase inhibitors (e.g., aspirin, acetaminophen, ibuprofen) for 7 days, from exercise training for 48 h, and from alcohol and caffeine consumption for ≥24 h before the acute test, and to maintain normal dietary habits for the 48 h before the test. To standardize nutritional status, participants were instructed to consume their typical evening meal 12-14 h prior to their acute test appointment, followed by a standardized liquid nutritional supplement 10-12 h prior to the appointment (liquid nutritional supplement: 8 fl oz, 350 kcal, 57% carbohydrate, 15% protein, and 28% fat; Ensure Plus; Abbott Laboratories, Columbus, OH). On the day of the acute test, participants remained fasted through their testing period [up to 4 h after the end of the acute bout, which represents a total fasting time ∼14-16 h (**Figure 1**)]. Only water was allowed after consumption of the liquid nutritional supplement. For those randomized to 24 h post-exercise biospecimen collections, participants followed the same visit preparation instructions as the day before the acute test, including consumption of the same evening meal and liquid nutritional supplement prior to their 24 h sampling appointment.

**Figure 1.**
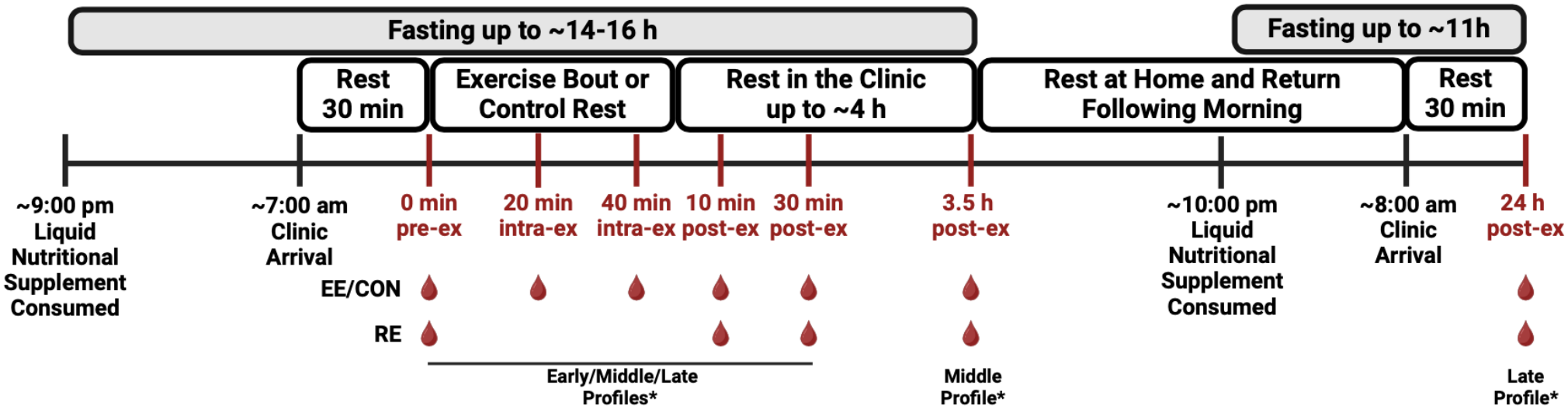
Timing of fasting, exercise, and blood sample collection during the baseline acute test. *Subset of participants had data collected at all of the post-exercise timepoints. CON, control group; EE, endurance exercise group; ex, exercise; RE, resistance exercise group

### Blood samples

During the acute test, blood samples were obtained from an antecubital vein across 7 timepoints relative to the acute exercise session (or rest for participants in the control group): pre-exercise, 20 min intra-exercise, 40 min intra-exercise, 10 min post-exercise, 30 min post-exercise, 3.5 h post-exercise, and 24 h post-exercise. Intra-exercise blood samples were not collected for participants randomized to RE. All participants were expected to provide samples prior to and during exercise at the relevant timepoints, and participants were randomized to post-exercise samples drawn early (30 min), middle (3.5 h), or late (24 h) after the conclusion of their exercise session. A subset of participants had data collected at all of the post-exercise timepoints. **Figure 1** illustrates the acute test timeline for blood sample collection.

For each blood draw, whole blood was collected into a syringe, transferred into several tubes, processed per specific guidelines, and stored at −80°C. In this analysis, nine circulating clinical analytes were studied. Plasma glucose, lactate, creatine kinase, glycerol, total ketones, and non-esterified fatty acids (NEFA) were analyzed using a DxC 600 clinical analyzer (Beckman-Coulter, Brea, CA). Immunoassays for plasma insulin and glucagon were performed with kits using a Quickplex SQ 120 imager (Meso Scale Diagnostics, Rockville, MD). Plasma cortisol assays were performed using kits from Alpco (Salem, NH) on a Molecular Devices M2e plate reader (San Jose, CA).

### Statistical analysis

Characteristics of participants were summarized by randomized exercise training group and by sex. The distribution of each analyte concentration was assessed at each timepoint with and without a log-2 transform (**Figures S1 and S2**). Based on these data, we applied the log-2 transform to each analyte prior to fitting statistical models.

Linear mixed models adjusted for sex (unbalanced across randomized exercise training group) and body mass index (BMI) were used to estimate mean concentrations of each analyte across all seven timepoints. Correlation between repeated measurements was modelled using an unstructured covariance matrix. Denominator degrees of freedom were estimated using the Kenward Roger approach. Sensitivity analyses additionally adjusted for study site and separately, for days between the last familiarization session and the baseline acute test in EE and RE groups only.

To evaluate whether the washout period after familiarization was sufficient, we compared mean pre-exercise concentrations of each analyte among the control, EE, and RE groups. To evaluate whether analyte concentrations remained stable in the control group during the designated rest period, we compared mean concentrations of each analyte across all timepoints. In secondary analyses, we evaluated whether exercise impacted analyte concentrations by testing whether the means of each analyte concentration were equal across all timepoints for participants in EE and RE groups versus the control group. In a descriptive analysis, we examined the timepoint at which each exercise training group obtained a minimum and maximum mean estimate. In exploratory analyses, we evaluated the impact of imbalanced counts of men and women in the control group by visualizing median and individual concentrations of each analyte across all seven timepoints for control group men and women, separately.

Analyses were coordinated using R version 4.6.1 with assistance from several R packages including “targets”, “tidyverse”, “mmrm”, and others (5–8). Hypothesis tests were two sided, and statistical significance was indicated by p < 0.05.

## RESULTS

A total of 175 participants (72.0% women) were included in the current analysis, with 37, 65, and 73 participants in the control, EE, and RE exercise groups, respectively. Some imbalance is noted for sex among the exercise training groups, with women comprising approximately 84% of the 37 controls and 67% of the 73 RE participants. At the pre-exercise timepoint, median concentrations of lactate were 0.8, 1.0, and 1.1 mmol/L for the control, EE, and RE group, respectively, and median concentrations of glucagon were 6.2, 7.6, and 11.1 pM (**Table 1**). Among women and men, median concentrations of creatine kinase were 99.0 and 166.0 IU/L, and median concentrations of glucagon were 7.8 and 12.5 pM, respectively (**Table 2**). Over 60% of women and over 80% of men in the exercise training groups were white (**Table S1** and **Table S2**, respectively). The median (25th, 75th percentile) number of days between the first familiarization session and baseline acute exercise test was 11 (10, 13) for RE and 9 (7, 10) for EE (**Table S3**), with 6 (5, 7) days between the last familiarization session and the baseline acute exercise test for both groups.

**Table 1.** Baseline characteristics at the pre-exercise timepoint by randomized exercise group.

| **Characteristic** | **Control<br>N = 37** | **Endurance<br>N = 65** | **Resistance<br>N = 73** |
|---|---|---|---|
| Age, years | 42.4 (15.2) | 41.5 (14.4) | 40.0 (15.1) |
| Sex |  |  |  |
| Female | 31 (83.8) | 46 (70.8) | 49 (67.1) |
| Male | 6 (16.2) | 19 (29.2) | 24 (32.9) |
| Race |  |  |  |
| White | 31 (83.8) | 44 (67.7) | 55 (75.3) |
| Black | 6 (16.2) | 14 (21.5) | 12 (16.4) |
| Asian | 0 (0.0) | 5 (7.7) | 4 (5.5) |
| Other | 0 (0.0) | 2 (3.1) | 1 (1.4) |
| Native American | 0 (0.0) | 0 (0.0) | 1 (1.4) |
| Ethnicity |  |  |  |
| Non Hispanic | 32 (86.5) | 52 (80.0) | 59 (80.8) |
| Hispanic | 5 (13.5) | 13 (20.0) | 14 (19.2) |
| Education |  |  |  |
| High School/Equivalent | 3 (8.1) | 9 (13.8) | 12 (16.4) |
| College | 23 (62.2) | 34 (52.3) | 37 (50.7) |
| Post Graduate | 10 (27.0) | 21 (32.3) | 17 (23.3) |
| Other | 1 (2.7) | 1 (1.5) | 7 (9.6) |
| Body mass index, kg/m<sup>2</sup> | 25.6 (3.6) | 26.6 (3.7) | 26.9 (3.9) |
| Glucose, mg/dL |  |  |  |
| Mean (SD) | 94.0 (11.0) | 95.3 (8.1) | 96.3 (9.0) |
| Median (IQR) | 93.0 (89.0, 99.0) | 94.0 (90.0, 100.0) | 96.5 (90.8, 101.0) |
| Lactate, mmol/L |  |  |  |
| Mean (SD) | 1.0 (0.4) | 1.0 (0.3) | 1.3 (0.7) |
| Median (IQR) | 0.8 (0.8, 1.2) | 1.0 (0.8, 1.1) | 1.1 (0.9, 1.3) |
| Ketones, umol/L |  |  |  |
| Mean (SD) | 158.8 (138.1) | 137.0 (130.3) | 125.2 (107.6) |
| Median (IQR) | 113.2 (54.1, 224.6) | 82.4 (52.8, 149.3) | 86.1 (55.2, 164.8) |
| NEFA, mmol/L |  |  |  |
| Mean (SD) | 0.6 (0.2) | 0.6 (0.3) | 0.5 (0.2) |
| Median (IQR) | 0.6 (0.4, 0.7) | 0.5 (0.4, 0.7) | 0.5 (0.4, 0.6) |
| **Characteristic** | **Control<br>N = 37** | **Endurance<br>N = 65** | **Resistance<br>N = 73** |
| Glycerol, mg/dL |  |  |  |
| Mean (SD) | 0.6 (0.3) | 0.6 (0.3) | 0.5 (0.2) |
| Median (IQR) | 0.5 (0.4, 0.7) | 0.5 (0.4, 0.8) | 0.5 (0.3, 0.6) |
| Insulin, pg/mL |  |  |  |
| Mean (SD) | 281.5 (224.1) | 301.6 (154.3) | 345.0 (190.2) |
| Median (IQR) | 221.0 (179.3, 316.0) | 263.0 (188.0, 360.0) | 308.0 (213.0, 433.5) |
| Glucagon, pM |  |  |  |
| Mean (SD) | 7.3 (4.0) | 9.2 (5.1) | 14.2 (22.6) |
| Median (IQR) | 6.2 (4.6, 8.9) | 7.6 (5.8, 11.6) | 11.1 (8.4, 14.1) |
| Cortisol, ug/dL |  |  |  |
| Mean (SD) | 13.2 (4.4) | 14.1 (5.0) | 14.4 (3.7) |
| Median (IQR) | 13.0 (10.5, 15.8) | 13.4 (11.7, 17.3) | 13.5 (11.8, 16.9) |
| Creatine Kinase, IU/L |  |  |  |
| Mean (SD) | 144.1 (184.9) | 124.0 (62.8) | 234.5 (356.6) |
| Median (IQR) | 104.0 (79.0, 153.0) | 108.0 (81.0, 150.0) | 129.0 (86.8, 228.3) |

Table values are mean (SD) for continuous variables (unless noted otherwise) and N (column percent) for categorical variables. IQR, interquartile range; NEFA, non-esterified fatty acids; SD, standard deviation

**Table 2.** Baseline characteristics at the pre-exercise timepoint by sex.

| **Characteristic** | **Female<br>N = 126** | **Male<br>N = 49** |
|---|---|---|
| Randomized exercise group |  |  |
| Control | 31 (24.6) | 6 (12.2) |
| Endurance | 46 (36.5) | 19 (38.8) |
| Resistance | 49 (38.9) | 24 (49.0) |
| Age, years | 40.8 (14.5) | 41.9 (15.8) |
| Race |  |  |
| White | 86 (68.3) | 44 (89.8) |
| Black | 29 (23.0) | 3 (6.1) |
| Asian | 8 (6.3) | 1 (2.0) |
| Other | 2 (1.6) | 1 (2.0) |
| Native American | 1 (0.8) | 0 (0.0) |
| Ethnicity |  |  |
| Non Hispanic | 103 (81.7) | 40 (81.6) |
| Hispanic | 23 (18.3) | 9 (18.4) |
| Education |  |  |
| High School/Equivalent | 17 (13.5) | 7 (14.3) |
| College | 74 (58.7) | 20 (40.8) |
| Post Graduate | 29 (23.0) | 19 (38.8) |
| Other | 6 (4.8) | 3 (6.1) |
| Body mass index, kg/m<sup>2</sup> | 26.5 (3.9) | 26.4 (3.5) |
| Glucose, mg/dL |  |  |
| Mean (SD) | 94.3 (9.6) | 98.2 (7.1) |
| Median (IQR) | 93.0 (88.0, 99.0) | 97.0 (92.0, 103.0) |
| Lactate, mmol/L |  |  |
| Mean (SD) | 1.1 (0.5) | 1.2 (0.6) |
| Median (IQR) | 1.0 (0.8, 1.2) | 1.0 (0.9, 1.2) |
| Ketones, umol/L |  |  |
| Mean (SD) | 134.6 (124.9) | 142.3 (119.5) |
| Median (IQR) | 84.7 (51.9, 164.2) | 93.7 (53.9, 200.8) |
| NEFA, mmol/L |  |  |
| **Characteristic** | **Female<br>N = 126** | **Male<br>N = 49** |
| Mean (SD) | 0.6 (0.2) | 0.5 (0.2) |
| Median (IQR) | 0.5 (0.4, 0.7) | 0.5 (0.4, 0.6) |
| Glycerol, mg/dL |  |  |
| Mean (SD) | 0.6 (0.3) | 0.5 (0.2) |
| Median (IQR) | 0.5 (0.4, 0.8) | 0.4 (0.3, 0.5) |
| Insulin, pg/mL |  |  |
| Mean (SD) | 326.4 (204.6) | 287.5 (126.5) |
| Median (IQR) | 266.0 (196.0, 384.5) | 257.0 (197.0, 350.0) |
| Glucagon, pM |  |  |
| Mean (SD) | 8.7 (4.6) | 16.2 (27.2) |
| Median (IQR) | 7.9 (5.6, 10.7) | 12.5 (8.9, 14.9) |
| Cortisol, ug/dL |  |  |
| Mean (SD) | 14.5 (4.4) | 13.0 (4.1) |
| Median (IQR) | 13.6 (11.8, 17.1) | 12.7 (11.0, 15.0) |
| Creatine Kinase, IU/L |  |  |
| Mean (SD) | 130.9 (128.5) | 284.0 (410.7) |
| Median (IQR) | 99.0 (77.0, 143.0) | 166.0 (125.0, 257.0) |

Table values are mean (SD) for continuous variables (unless noted otherwise) and N (column percent) for categorical variables. IQR, interquartile range; NEFA, non-esterified fatty acids; SD, standard deviation

At the pre-exercise timepoint, concentrations of lactate, glycerol, glucagon, and creatine kinase differed between at least two of the three randomized groups (**Figure 2**). Relative to control, the RE group had higher lactate and glucagon concentrations [sex- and BMI-adjusted mean concentration ratios (95% CI): lactate, 1.18 (1.02, 1.36); glucagon, 1.55 (1.27, 1.88)], whereas EE estimates were closer to control [lactate, 1.01 (0.88, 1.17); glucagon, 1.14 (0.93, 1.40)]. For glycerol and creatine kinase, estimates relative to control were: glycerol, EE: 1.06 (0.87, 1.29), RE: 0.86 (0.71, 1.05); creatine kinase, EE: 0.89 (0.70, 1.13), RE: 1.19 (0.94, 1.51). In sensitivity analyses, the percent change in estimates after adjustment for study site was less than 3%. Similarly, when comparing EE versus RE pre-exercise estimates, adjustment for days between the last familiarization session and the baseline acute test had minimal impact on the estimated ratios, with percent change less than 2% relative to the unadjusted results (see **Figure S3** for adjusted and unadjusted estimates).

**Figure 2.**
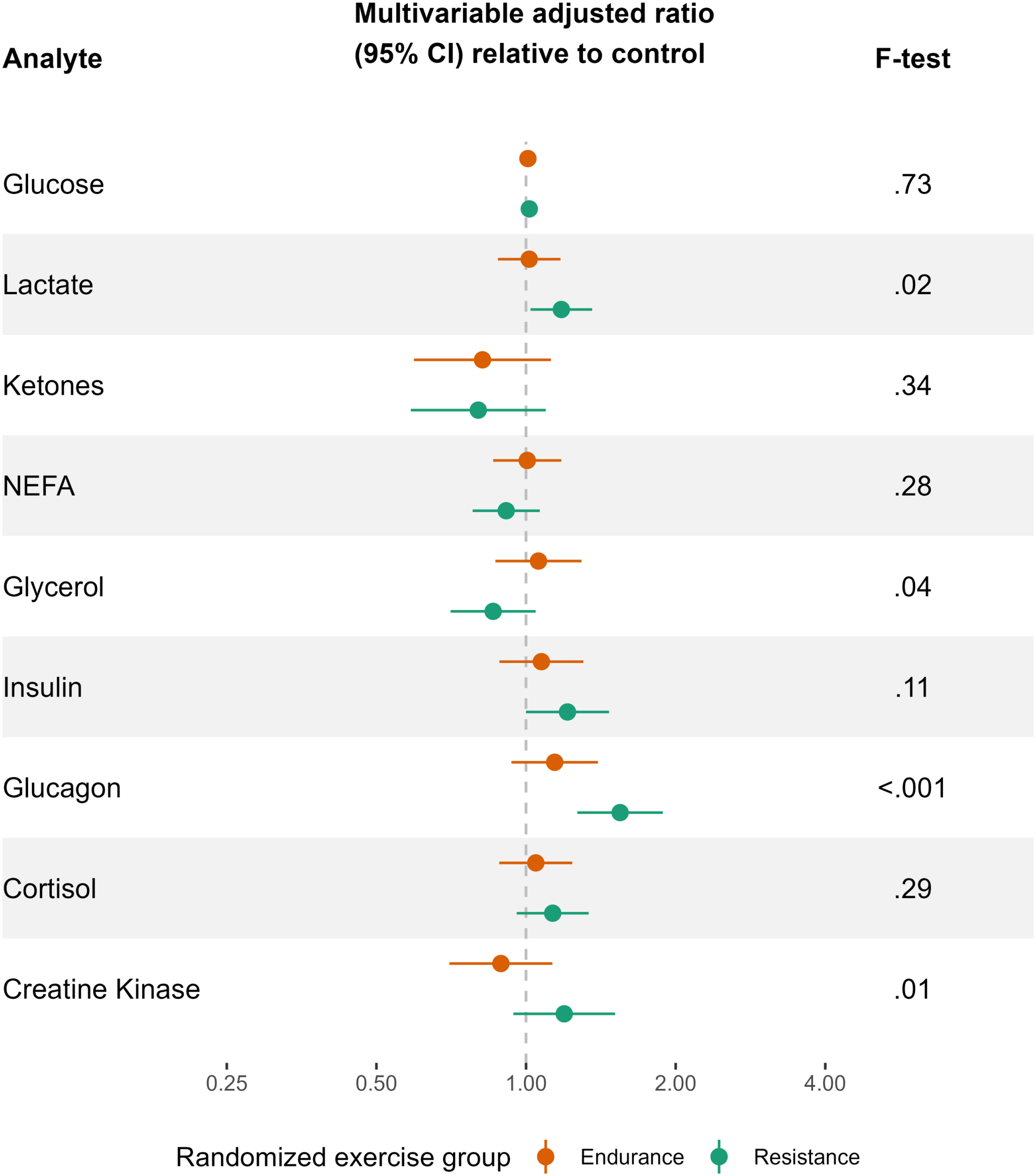
Sex and body mass index adjusted means and 95% CI for plasma clinical analytes *relative to the control group* for the pre-exercise timepoint of the baseline acute test. Model estimates are adjusted for sex and body mass index. F-test shows p-values testing the hypothesis that control = endurance (orange) and control = resistance (green). CI, confidence interval; NEFA, non-esterified fatty acids

Within the control group, NEFA concentrations rose by the 20-min timepoint and remained elevated through the 3.5-h timepoint. Glycerol concentrations were elevated at the 20-min timepoint and again from the 10-min through 3.5-h post-rest timepoints (**Figure 3**). At 3.5 h, glucose and insulin concentrations decreased and ketone concentrations increased relative to the preceding timepoints, consistent with the 14-16 h fasting period (**Figure 3**). Among individuals in the control group, there was no clear evidence to suggest that imbalance or outlying values had overly influenced inferences related to our primary hypotheses (**Figures S4-S6**). The control group had a non-zero mean difference compared to EE or RE in each of the nine analytes for at least one timepoint (**Figure 4**). For each of the three randomized groups, mean glucose concentration was lowest at 3.5 h post-exercise, while mean ketone and creatine kinase concentrations were highest at 3.5 h and 24 h after the exercise bout (or rest period for control), respectively. Mean cortisol, glycerol, and insulin concentrations peaked at the 10-min post-exercise timepoint for the EE and RE groups.

**Figure 3.**
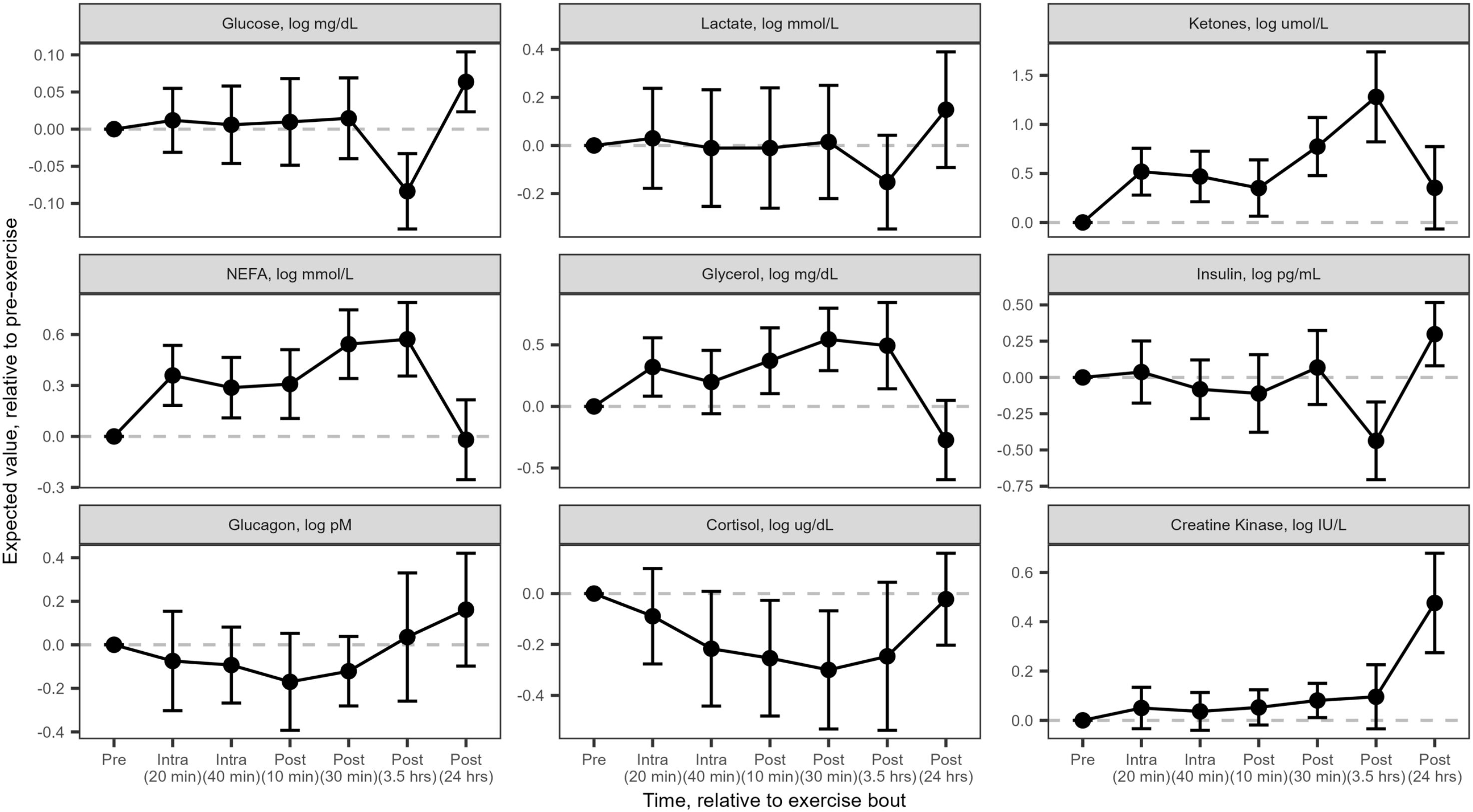
Adjusted means and 95% CI for plasma clinical analytes during the baseline acute test *within the control group*, relative to concentrations at the pre-rest period timepoint. Model estimates are adjusted for sex and body mass index. CI, confidence interval; NEFA, non-esterified fatty acids

**Figure 4.**
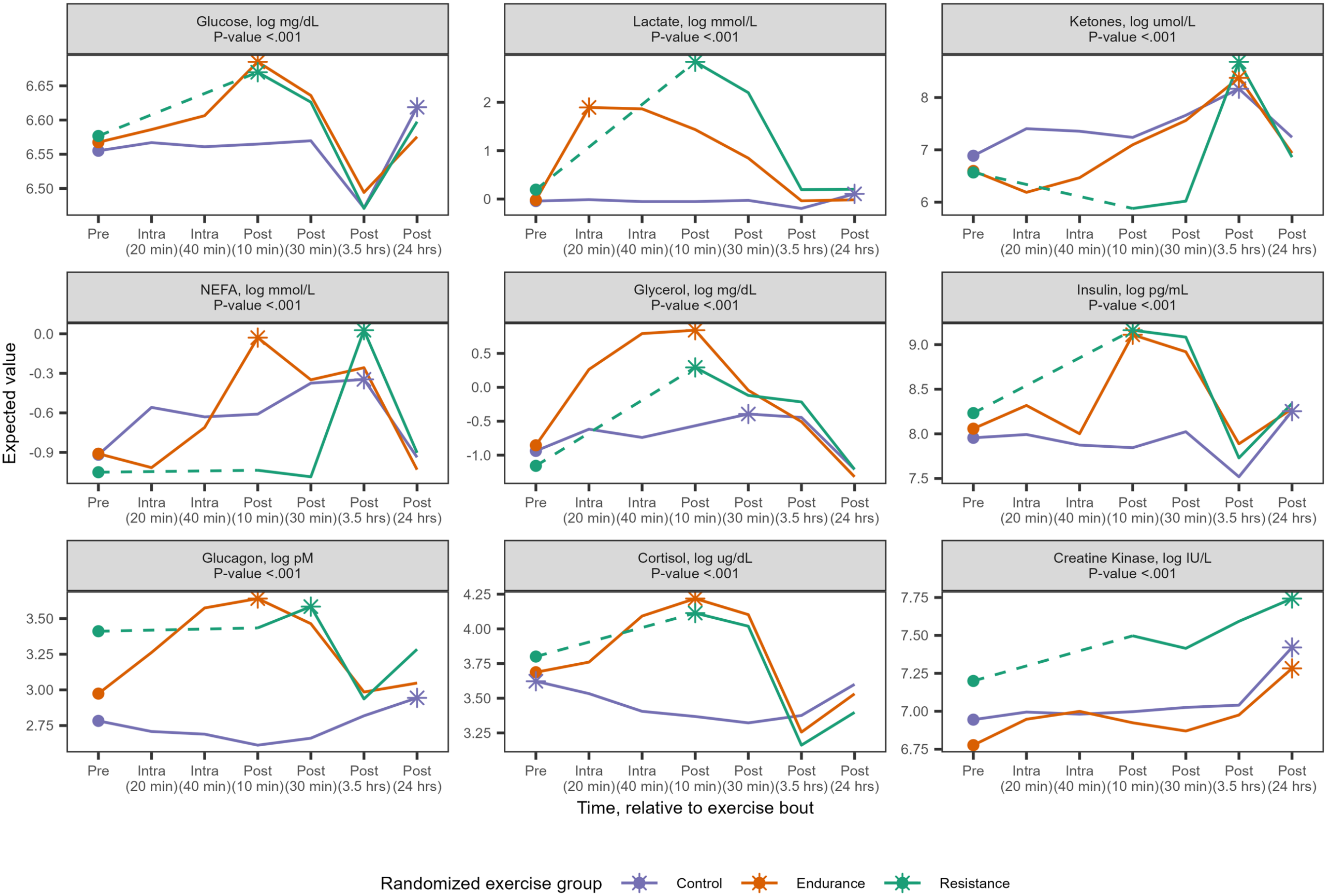
Adjusted means for plasma clinical analytes during the baseline acute test. Model estimates are adjusted for sex and body mass index. Asterisks indicate estimated peak for each randomized exercise group. P-values are generated from a test for at least one difference at non-pre-exercise timepoints between all three randomized exercise training groups. Dashed lines connect pre-exercise to post-exercise timepoints for the resistance exercise group, which had no intra-exercise samples. Blue = non-exercise control group; orange = endurance exercise group; green = resistance exercise group. NEFA, non-esterified fatty acids

## DISCUSSION

In the MoTrPAC pre-suspension cohort, pre-exercise concentrations of some circulating clinical analytes differed between exercise and control groups after the planned washout period, consistent with residual effects of familiarization. In the non-exercise control group, several analyte concentrations did not remain stable during the acute test; instead, 14-16 h of fasting produced a notable metabolic switch from glucose to fatty acid metabolism. Residual familiarization effects can alter the pre-exercise values against which exercise responses are measured, and fasting effects can be difficult to disentangle from exercise responses. Mixed modeling approaches that span all timepoints and include a time-matched non-exercise control group allow studies to account for both effects.

The MoTrPAC protocol specified the 5- to 8-day washout after the last familiarization session to allow recovery from potential exercise-induced inflammation (3). Our primary objective was to test whether the washout period was sufficient. Even after a median washout of 6 days, pre-exercise concentrations of lactate, glycerol, glucagon, and creatine kinase differed between at least two randomized groups. Where the exercise groups differed from control, the differences were larger in the RE group than in the EE group, consistent with a mode-specific residual effect of familiarization. To examine whether the number of days between the last familiarization session and the baseline acute test influenced the group differences, we performed a sensitivity analysis. After adjustment for washout duration, the estimated ratios comparing EE with RE changed by less than 2%. Group differences persisting after the planned washout suggest that two or three familiarization sessions can leave a residual metabolic signature at baseline testing, and future studies should account for exercise familiarization when interpreting baseline metabolic measures.

The larger differences in the RE group may reflect the nature of RE familiarization. The EE sessions involved 20 min of submaximal, concentric-dominant cycling, whereas the RE sessions included 1-RM testing and sets to volitional fatigue across 8 exercises – an unaccustomed eccentric load for sedentary adults. Unaccustomed eccentric loading induces muscle damage and raises circulating creatine kinase, which typically peaks 1-4 days after exercise and can remain elevated for up to one week (9, 10). Previous studies have documented wide interindividual variability in the creatine kinase response to eccentric exercise, with a small number of individuals whose larger increases drive most of the group-level rise (11). Our data are consistent with this variability: creatine kinase concentrations in the RE group exhibited a wide, right-skewed distribution (**Table 1**).

In this analysis, we observed a complex interplay between fasting state and exercise-induced effects on circulating analyte concentrations. Participants consumed their liquid nutritional supplement 10-12 h prior to reporting to the clinic for the acute test. During the acute test, the non-exercise control group exhibited an increase in circulating ketones, NEFA, and glycerol and a decrease in glucose and insulin at the 3.5-h timepoint relative to pre-rest – consistent with a marked shift in substrate utilization after 14-16 h of fasting (**Figure 3**) (12–14). Because concentrations of these analytes in the EE and RE groups resembled those of the control group at the 3.5-h timepoint, the relative effects of fasting versus exercise could not be disentangled.

These findings prompted an important protocol change in the main MoTrPAC trial. Previously, the control group’s post-intervention acute test did not include temporal biospecimen collections beyond the pre-exercise timepoint. In May 2024, the MoTrPAC Steering Committee approved, for the remaining control participants, post-intervention assessment timepoints to mirror the exercise groups’ temporal sampling profiles. The revised protocol allows evaluation of fasting effects on molecular responses in the absence of acute and chronic exercise, which informs interpretation of exercise training-induced molecular responses. Thus, future studies should consider the influence of the fasting state before and during an acute exercise bout on temporal molecular responses.

In this low disease burden adult population, the fasting-induced ketosis measurable at 14-16 h of fasting in the control group also provides insight for intermittent fasting studies. Previous research describes the body’s preferential shift (*i.e.,* metabolic switch) from glucose utilization to NEFA and ketones as typically occurring 12-36 h into fasting (13). The timing of this switch depends upon both the liver glycogen content at the start of the fast and on the amount of energy expenditure during the fast. Notably in our study, there was a modest ketosis at ∼12 h of fasting (30-min post-rest timepoint) and a more profound effect at 14-16 h of fasting (3.5-h post-rest timepoint), which regressed by the 24 h post-rest timepoint following re-feeding. The difference between 12 h and 14 to 16 h of fasting was more striking for concentrations of insulin and glucose (**Figures 3, 4**). By design, the clinical analyte panel included glycerol, NEFA, and ketones to capture the temporal profile of lipid mobilization and oxidation: glycerol reflects the onset of lipolysis, NEFA reflects fully engaged lipolysis, and ketones reflect hepatic fatty acid oxidation. In the EE group, the sequence unfolded across the acute test, with glycerol rising by 20 min of exercise, NEFA rising by 40 min, and ketones peaking at 3.5 h post-exercise (**Figure 4**). In the control group, glycerol and NEFA concentrations were elevated by the 20-min timepoint and then plateaued, whereas ketone concentrations continued to rise and peaked at the 3.5-h timepoint (**Figure 3**). These observations imply that only 12 h of fasting in this population may be insufficient to maximize the fasting-induced switch from glucose to fatty acid metabolism.

### Protocol decisions and considerations

Every protocol decision in a study as complex as MoTrPAC involves trade-offs that shape how findings should be interpreted. In designing the MoTrPAC protocol, investigators weighed the need for exercise familiarization sessions against the timing of those sessions relative to the baseline acute exercise bout. Participants needed to remain naïve to exercise training yet become familiar enough with the equipment, movements, and sensations of their randomized exercise mode to complete the baseline acute bout at the prescribed intensity, such that the bout mimicked a training session. Because familiarization may leave residual effects on pre-exercise measures, future protocols and analyses should account for the timing of familiarization relative to baseline sampling.

In addition, the MoTrPAC consortium standardized participants’ nutritional status before and during the acute test across clinical study sites by providing a liquid meal 10-12 h before baseline biospecimen collection, with fasting continuing for up to 4 h post-exercise. The liquid meal was intended to standardize final nutrient intake and fasting duration across participants (3). However, the meal timing extended the fast to 14-16 h – long enough to produce a fasting-induced metabolic switch that overlapped with exercise-induced responses (**Figure 4**). Including a non-exercise control group with the same temporal sampling as the exercise groups allowed the fasting effect to be identified. Analyses and interpretations of MoTrPAC acute exercise and exercise training data must therefore account for fasting-induced responses by examining the temporal responses in the non-exercise control group.

### Limitations

This report presents analyses and results for 175 participants randomized before the MoTrPAC study was suspended due to the COVID-19 pandemic. The main post-suspension MoTrPAC study includes 1,541 participants randomized under a slightly modified protocol (3). The current paper focuses on evaluating feasibility and generating hypotheses for the main study. Results should be interpreted with caution for several reasons: 1) small sample sizes reduce the power to detect even moderate effects (15); 2) simple randomization of small groups can create imbalances in both known and unknown confounders (16, 17); and 3) NIH initiatives have long emphasized caution in interpreting small studies to enhance reproducibility (18).

Although blocked randomization with site-based stratification was employed, study site discrepancies in regulatory approvals, start-up times, and pandemic-related interruptions resulted in imbalanced and small sample sizes. Specific limitations in the baseline (pre-intervention) data presented here include: 1) subgroup sample sizes based on intervention group, sex, and timepoint as small as 4 participants; and 2) limited generalizability, as 50% of controls with biosamples were randomized at two of the 10 sites, and 74% of participants at four sites. In addition, no exercise group completed the baseline acute test without familiarization sessions, so residual familiarization effects could not be separated from exercise effects at post-exercise timepoints.

## Conclusions

Even after a planned washout period, pre-exercise concentrations of lactate, glycerol, glucagon, and creatine kinase differed among randomized groups, particularly in the RE group, consistent with residual effects of exercise familiarization. In the non-exercise control group, ketone, NEFA, and glycerol concentrations increased and glucose and insulin concentrations decreased at the 3.5-h timepoint, reflecting the metabolic effects of 14-16 h of fasting and likely partially masking the effects of exercise at this timepoint. Although the small, imbalanced pre-suspension cohort and the absence of an exercise group without familiarization limit inference, these findings generate testable hypotheses for the full MoTrPAC cohort. The findings also emphasize the importance of including a non-exercise control group with temporal sampling both before and after the intervention period and of applying a comprehensive mixed modelling approach to the temporal responses to exercise. Both elements have important implications for developing appropriate analytic frameworks to evaluate acute exercise and exercise training effects in MoTrPAC and future studies adopting the MoTrPAC protocol.

## Data Availability

Data used in the preparation of this article were obtained from the Molecular Transducers of Physical Activity Consortium (MoTrPAC) database, which is available for public access at motrpac-data.org. The specific collection versions are analysis/human-precovid-sed-adu/c2.0 and phenotype/humanprecovid-sed-adu/c3.0.

## ACKNOWLEDGEMENTS

The authors thank the MoTrPAC participants and staff. Figure 1 created with BioRender and published with permission [Ross, LM (2025) agreement number GB27RQZN6V https://BioRender.com/j46x643]. The adult protocol and manuals of procedures are available at links for the MoTrPAC DataHub (select Resources/ Methods) provided at https://motrpac-data.org/methods.

## MoTrPAC Study Group Authors

Hiba AbouAssi, Joshua N. Adkins, Brian J. Andonian, Marcas M. Bamman, Jerry Barnes, Bryan C. Bergman, Daniel H. Bessesen, Thomas W. Buford, Brandon Bukas, Haiying Chen, Shyh-Huei Chen, Katherine A. Collins-Bennett, Tiffany M. Cortes, Gary R. Cutter, Shannon S. Emilson, Facundo M. Fernández, David A. Gaul, Catherine Gervais, Leora Henkin, Joseph A. Houmard, Fang-Chi Hsu, Kim M. Huffman, John M. Jakicic, Catherine M. Jankowski, Christopher A. Jin, Neil M. Johannsen, Wendy M. Kohrt, Edward L. Melanson, Kerrie L. Moreau, John Nichols, Barbara J. Nicklas, David Popoli, Blake B. Rasmussen, Eric Ravussin, Eric W. Reynolds, Renee Rogers, Scott Rushing, Irene E. Schauer, Allison Stepanenko, Cynthia L. Stowe, Elena Volpi, Michael P. Walkup, and Ashley Xia.

## MoTrPAC Study Group Acknowledgements

The following are acknowledged for their additional contributions to the MoTrPAC Study Group:

### Duke University

Kelsey Belski, William C. Bennett, Florence Briones, Johanna L. Johnson, Lorrie Penry, Cris Slentz, Alyssa M. Sudnick, Leslie Willis

### Georgia Institute of Technology

Carter Asef, Samuel G. Moore

### The University of Alabama at Birmingham

JT Bennett, Alexis Dunning, Amber Gargus, Kaleen Lavin, Jeremy McAdam, Amy Miller, Jake Mintz, Brandon Peoples, Gina Seay, Craig Tuggle, Sufen Yang

### University of Colorado Anschutz Medical Campus

Nicole Adams, Caitlin Allison, Matthew Babcock, David Calabrese, Zachary S. Clayton, Melanie Cree-Green, Andrew Espinoza, Laurel Gustafson, Jere’ Hamilton, Andrew Hepler, Brandon Kassel, Vincent Khuu, Adrian Loubriel, Kate Meadows, Adam Orynczak, Ruby Pressl, Rhett Turner, Ryan Wendell

### University of Pittsburgh

Kelly Allsup, Susan Barr, Tom Byers, Gina Cappa, Caitlin Cheruka, Audrey Collins, Rebecca Danchenko, Julia Dauberger, Daniel E. Forman, Madeline Hain, Ronald Jackson, Erin Kershaw, Andrea Kozai, Marissa Marcin, Alyssa Mathews, Anne Newman, Brad Nindl, Rohan Shah, Deanna Spaw, Maja Stefanovic-Racic, Anthony Weakland, Zach Wilson

### Wake Forest University School of Medicine

Joseph Rigdon, Jeremy Rogers, Santiago Saldana, Debbie Steinberg, Jennifer W. Talton

## AUTHOR CONTRIBUTIONS

LMR, NM, CBN, WEK, MEM, and BCJ conceived and designed research; NM and WEK performed experiments; CGS, MJM, DL, and BCJ analyzed data; LMR, CBN, WEK, MEM, and BCJ interpreted results of experiments; LMR, CGS, and BCJ prepared figures; LMR, WEK, MEM, and BCJ drafted manuscript; LMR, CGS, MJM, DL, NM, CBN, WEK, MEM, and BCJ edited and revised manuscript and approved the final version.

## DECLARATION OF GENERATIVE AI AND AI-ASSISTED TECHNOLOGIES IN THE MANUSCRIPT PREPARATION PROCESS

During the preparation of this work, the authors used Claude (Anthropic) to improve clarity and check the internal consistency of the text. After using this tool, the authors reviewed and edited the content as needed and take full responsibility for the content of the published article.

---

**Figure S1.**
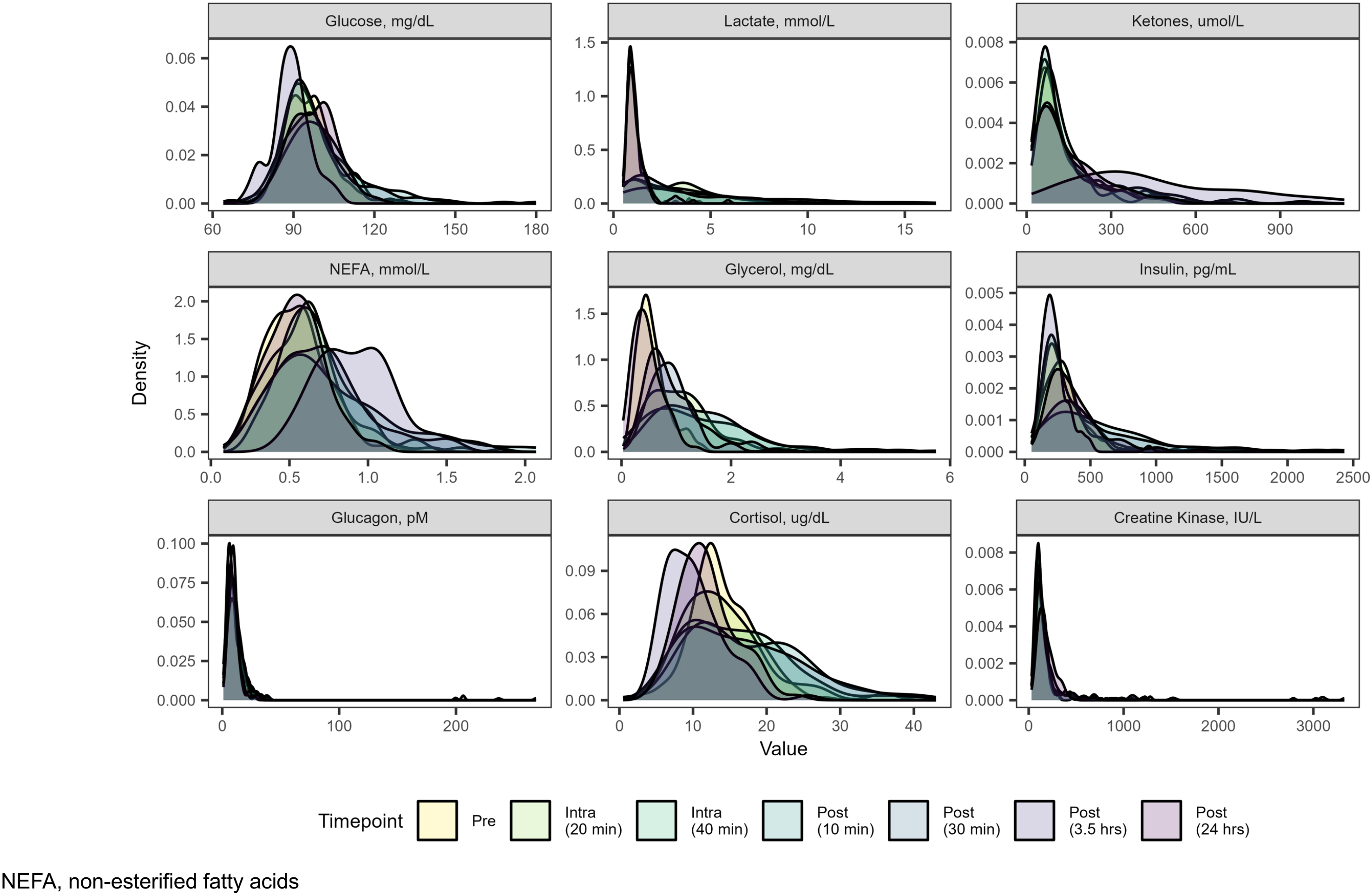
Distribution of plasma clinical analytes across timepoints during the baseline acute test for all participants (untransformed).

**Figure S2.**
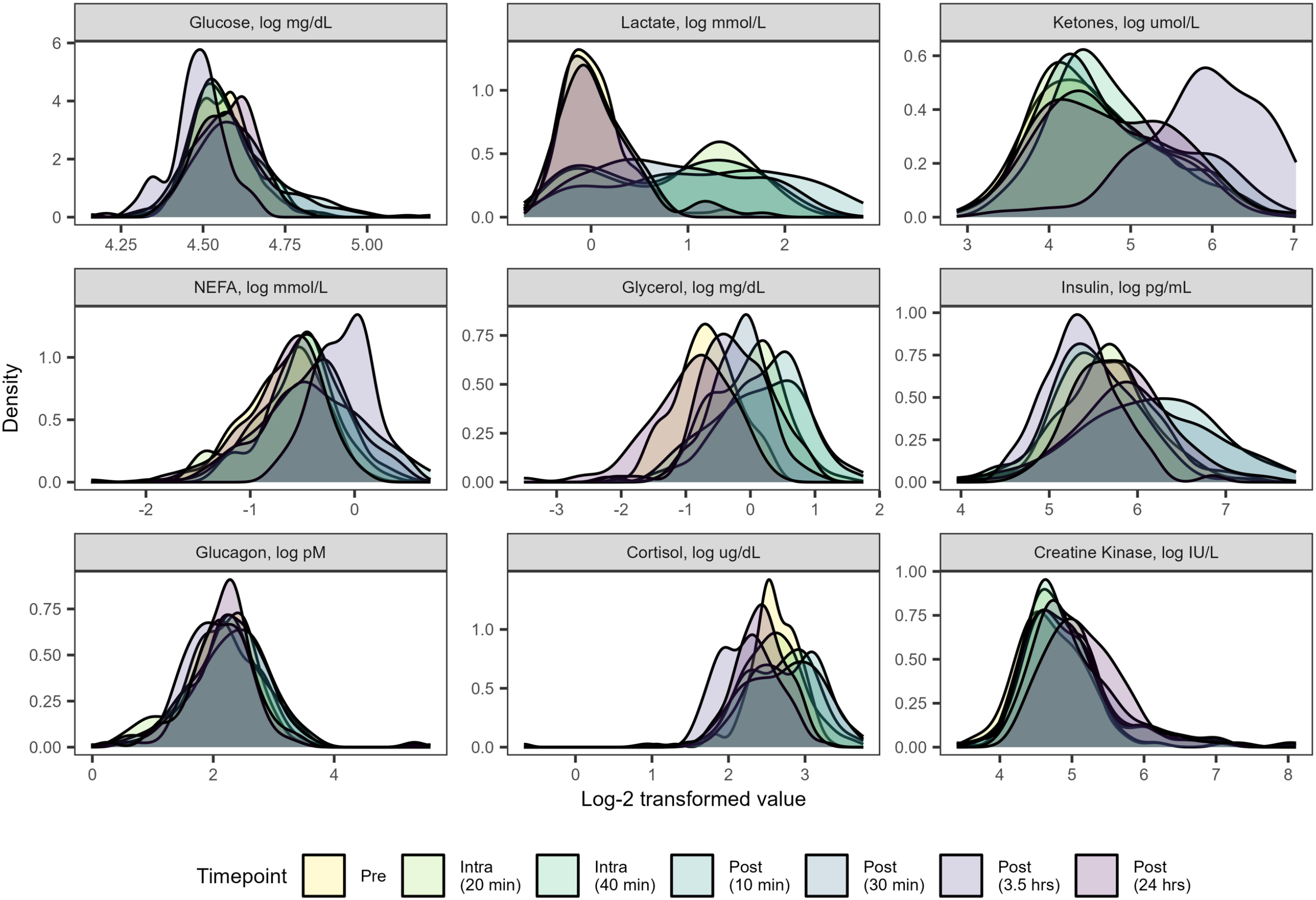
Distribution of plasma clinical analytes across timepoints during the baseline acute test for all participants (log-2 transformed). NEFA, non-esterified fatty acids

**Figure S3.**
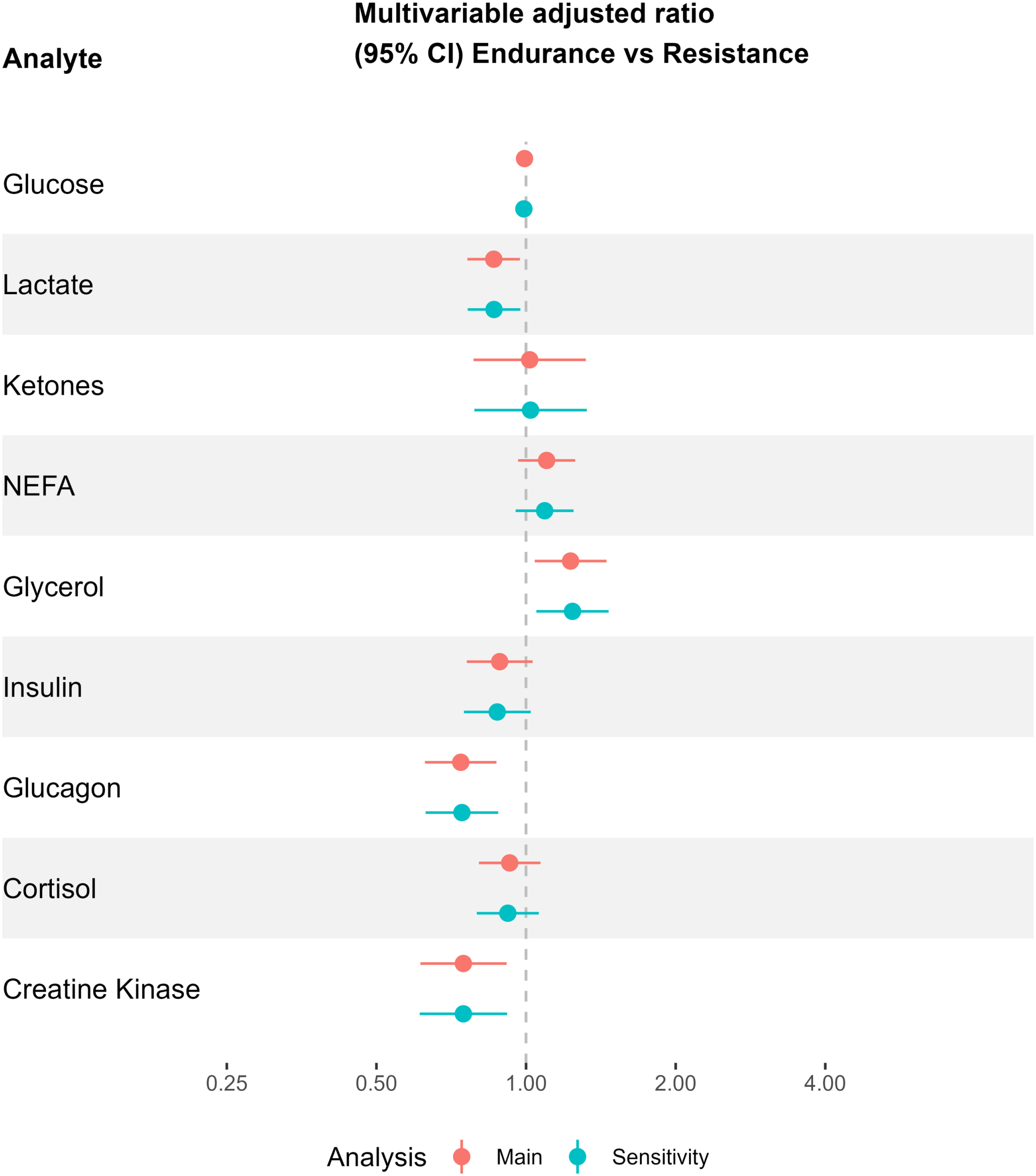
Sensitivity analysis of the pre-exercise ratio of mean plasma clinical analyte concentrations in the endurance versus resistance exercise groups at the baseline acute test. Points show adjusted ratios and lines show 95% CIs; ratios above 1 indicate higher concentrations in the endurance group. Main analysis estimates are adjusted for sex and body mass index (coral). Sensitivity analysis estimates are additionally adjusted for days between the last familiarization session and the baseline acute test (teal). CI, confidence interval; NEFA, non-esterified fatty acids.

**Figure S4.**
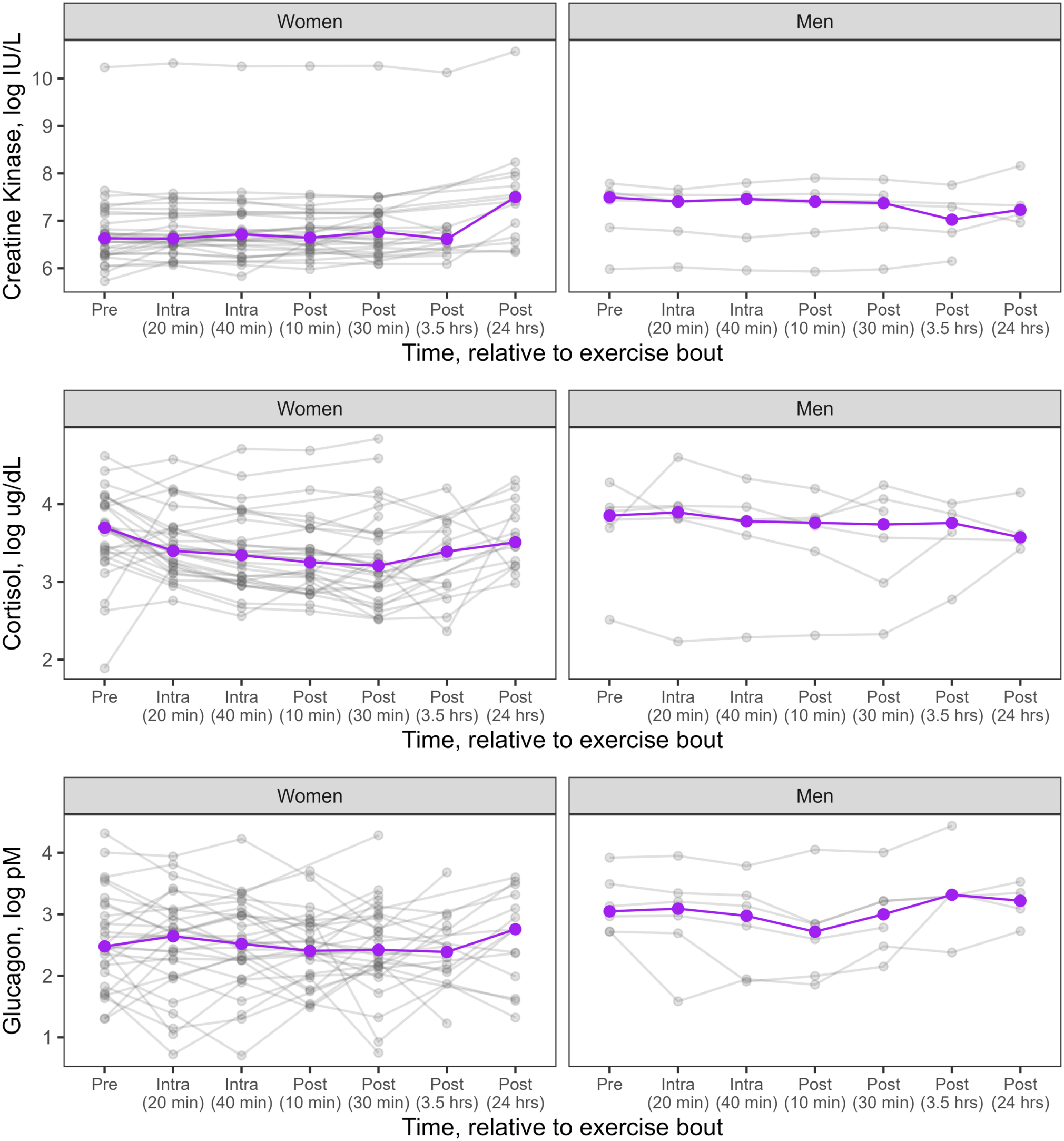
Plasma creatine kinase (top panels), cortisol (middle panels), and glucagon (bottom panels) concentrations among participants in the control group by sex during the baseline acute test. Purple line represents median value. Gray lines represent individual participant data.

**Figure S5.**
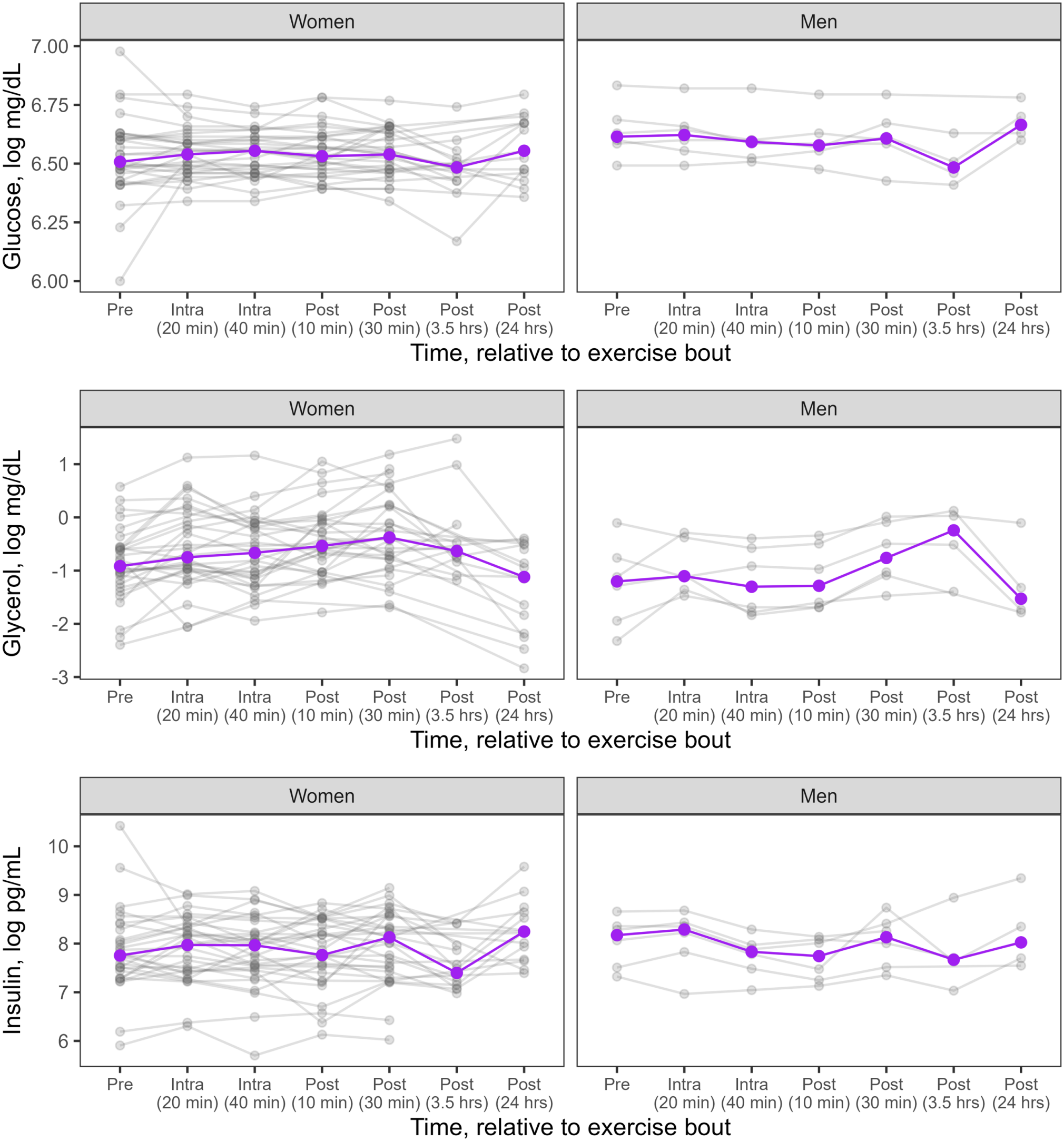
Plasma glucose (top panels), glycerol (middle panels), and insulin (bottom panels) concentrations among participants in the control group by sex during the baseline acute test. Purple line represents median value. Gray lines represent individual participant data.

**Figure S6.**
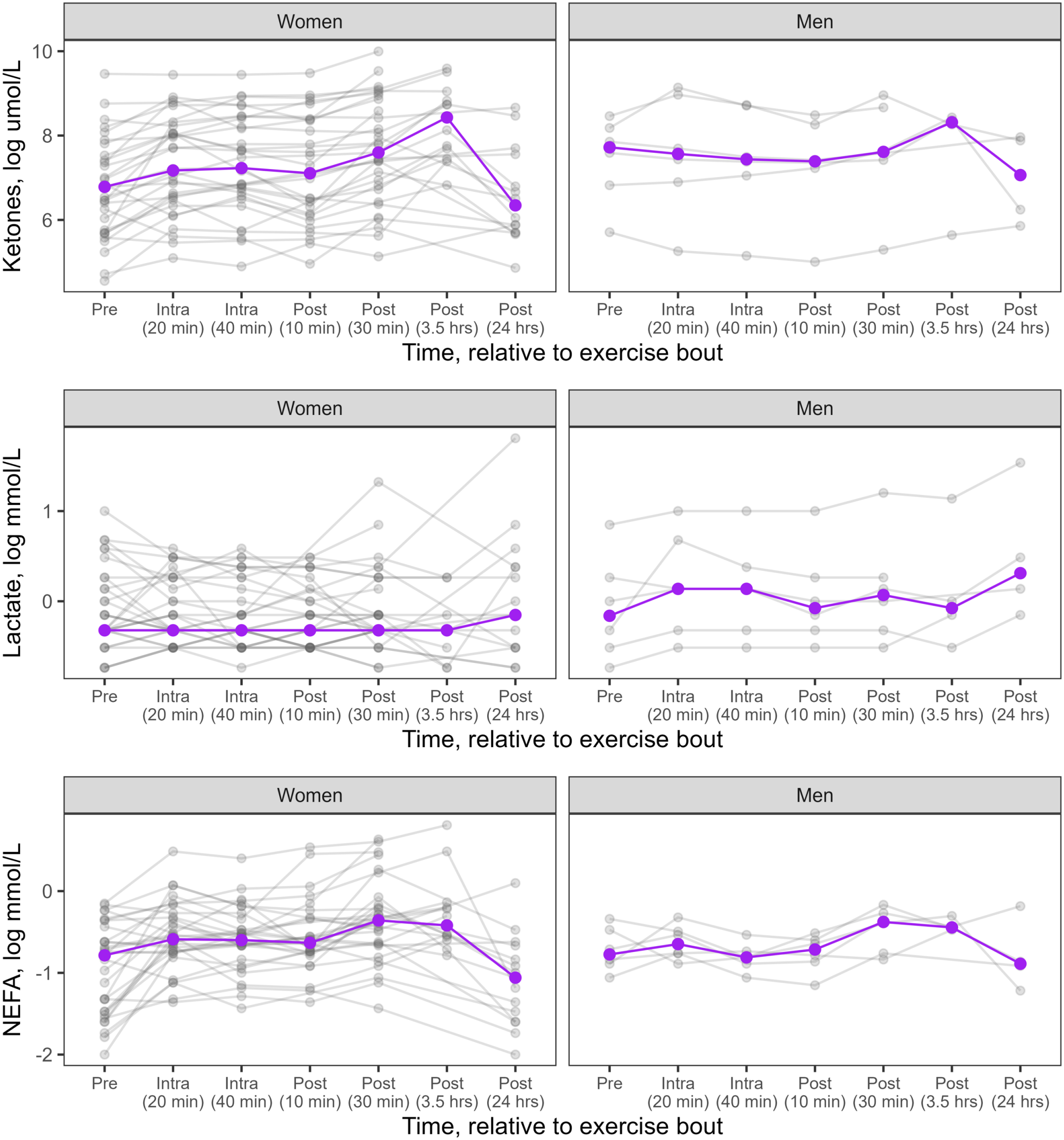
Plasma ketones (top panels), lactate (middle panels), and non-esterified fatty acids (NEFA; bottom panels) concentrations among participants in the control group by sex during the baseline acute test. Purple line represents median value. Gray lines represent individual participant data.

**Table S1.**
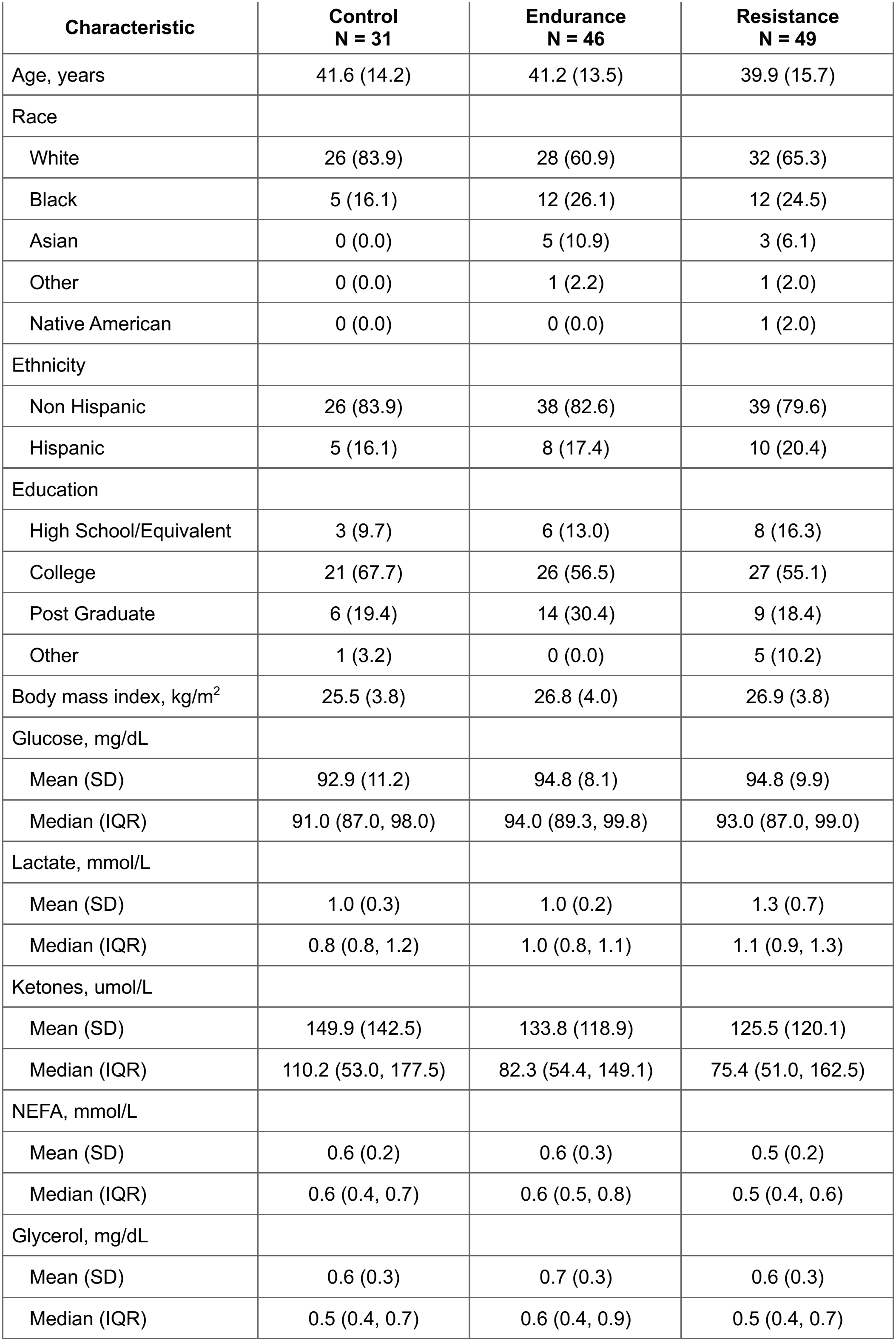
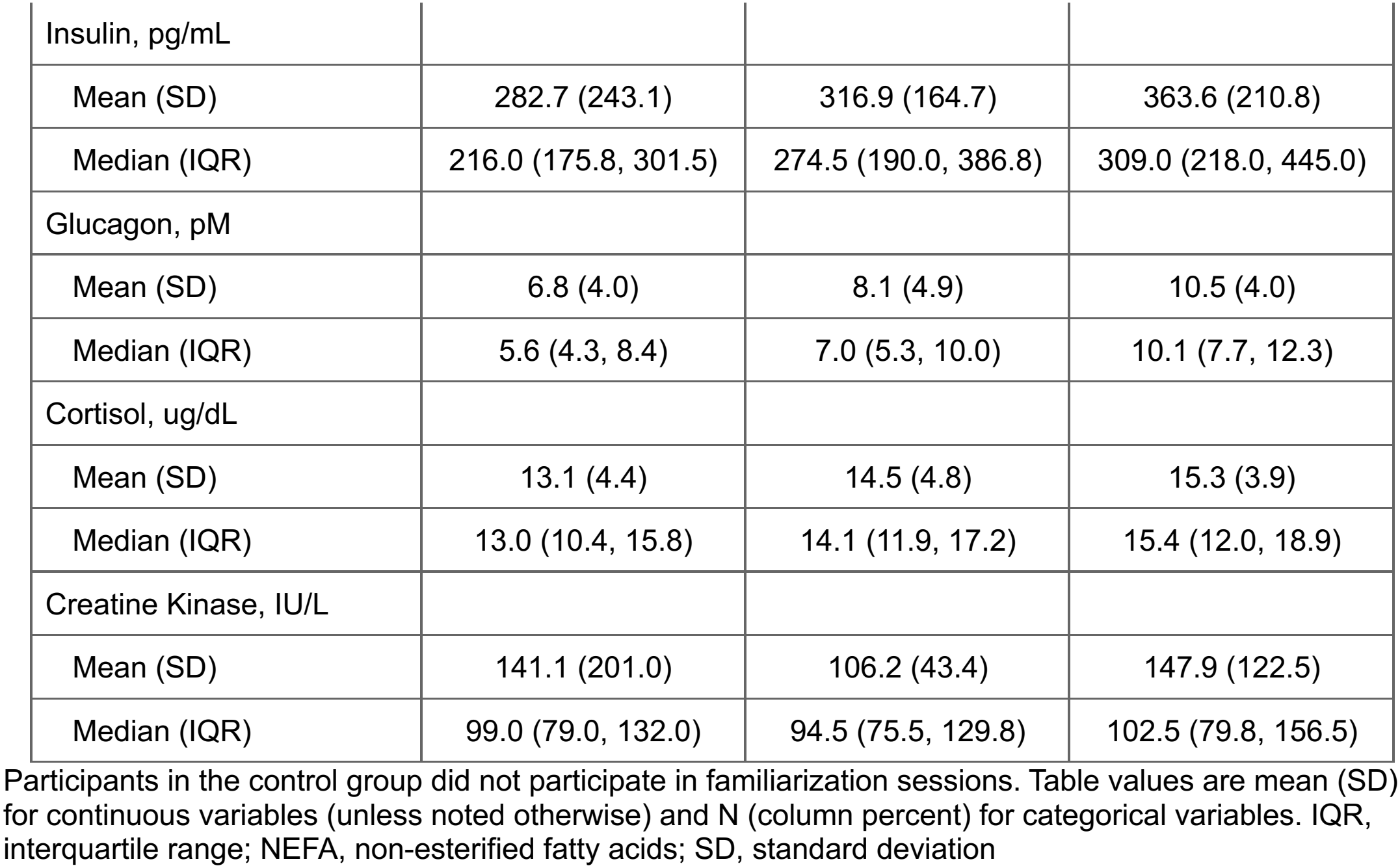
Baseline characteristics of female participants stratified by randomized exercise group.

| **Characteristic** | **Control<br>N = 31** | **Endurance<br>N = 46** | **Resistance<br>N = 49** |
|---|---|---|---|
| Age, years | 41.6 (14.2) | 41.2 (13.5) | 39.9 (15.7) |
| Race |  |  |  |
| White | 26 (83.9) | 28 (60.9) | 32 (65.3) |
| Black | 5 (16.1) | 12 (26.1) | 12 (24.5) |
| Asian | 0 (0.0) | 5 (10.9) | 3 (6.1) |
| Other | 0 (0.0) | 1 (2.2) | 1 (2.0) |
| Native American | 0 (0.0) | 0 (0.0) | 1 (2.0) |
| Ethnicity |  |  |  |
| Non Hispanic | 26 (83.9) | 38 (82.6) | 39 (79.6) |
| Hispanic | 5 (16.1) | 8 (17.4) | 10 (20.4) |
| Education |  |  |  |
| High School/Equivalent | 3 (9.7) | 6 (13.0) | 8 (16.3) |
| College | 21 (67.7) | 26 (56.5) | 27 (55.1) |
| Post Graduate | 6 (19.4) | 14 (30.4) | 9 (18.4) |
| Other | 1 (3.2) | 0 (0.0) | 5 (10.2) |
| Body mass index, kg/m<sup>2</sup> | 25.5 (3.8) | 26.8 (4.0) | 26.9 (3.8) |
| Glucose, mg/dL |  |  |  |
| Mean (SD) | 92.9 (11.2) | 94.8 (8.1) | 94.8 (9.9) |
| Median (IQR) | 91.0 (87.0, 98.0) | 94.0 (89.3, 99.8) | 93.0 (87.0, 99.0) |
| Lactate, mmol/L |  |  |  |
| Mean (SD) | 1.0 (0.3) | 1.0 (0.2) | 1.3 (0.7) |
| Median (IQR) | 0.8 (0.8, 1.2) | 1.0 (0.8, 1.1) | 1.1 (0.9, 1.3) |
| Ketones, umol/L |  |  |  |
| Mean (SD) | 149.9 (142.5) | 133.8 (118.9) | 125.5 (120.1) |
| Median (IQR) | 110.2 (53.0, 177.5) | 82.3 (54.4, 149.1) | 75.4 (51.0, 162.5) |
| NEFA, mmol/L |  |  |  |
| Mean (SD) | 0.6 (0.2) | 0.6 (0.3) | 0.5 (0.2) |
| Median (IQR) | 0.6 (0.4, 0.7) | 0.6 (0.5, 0.8) | 0.5 (0.4, 0.6) |
| Glycerol, mg/dL |  |  |  |
| Mean (SD) | 0.6 (0.3) | 0.7 (0.3) | 0.6 (0.3) |
| Median (IQR) | 0.5 (0.4, 0.7) | 0.6 (0.4, 0.9) | 0.5 (0.4, 0.7) |
| Insulin, pg/mL |  |  |  |
| Mean (SD) | 282.7 (243.1) | 316.9 (164.7) | 363.6 (210.8) |
| Median (IQR) | 216.0 (175.8, 301.5) | 274.5 (190.0, 386.8) | 309.0 (218.0, 445.0) |
| Glucagon, pM |  |  |  |
| Mean (SD) | 6.8 (4.0) | 8.1 (4.9) | 10.5 (4.0) |
| Median (IQR) | 5.6 (4.3, 8.4) | 7.0 (5.3, 10.0) | 10.1 (7.7, 12.3) |
| Cortisol, ug/dL |  |  |  |
| Mean (SD) | 13.1 (4.4) | 14.5 (4.8) | 15.3 (3.9) |
| Median (IQR) | 13.0 (10.4, 15.8) | 14.1 (11.9, 17.2) | 15.4 (12.0, 18.9) |
| Creatine Kinase, IU/L |  |  |  |
| Mean (SD) | 141.1 (201.0) | 106.2 (43.4) | 147.9 (122.5) |
| Median (IQR) | 99.0 (79.0, 132.0) | 94.5 (75.5, 129.8) | 102.5 (79.8, 156.5) |

Participants in the control group did not participate in familiarization sessions. Table values are mean (SD) for continuous variables (unless noted otherwise) and N (column percent) for categorical variables. IQR, interquartile range; NEFA, non-esterified fatty acids; SD, standard deviation

**Table S2.** Baseline characteristics of male participants stratified by randomized exercise group.

| **Characteristic** | **Control<br>N = 6** | **Endurance<br>N = 19** | **Resistance<br>N = 24** |
|---|---|---|---|
| Age, years | 46.7 (20.6) | 42.4 (16.8) | 40.3 (14.1) |
| Race |  |  |  |
| White | 5 (83.3) | 16 (84.2) | 23 (95.8) |
| Black | 1 (16.7) | 2 (10.5) | 0 (0.0) |
| Asian | 0 (0.0) | 0 (0.0) | 1 (4.2) |
| Other | 0 (0.0) | 1 (5.3) | 0 (0.0) |
| Ethnicity |  |  |  |
| Non Hispanic | 6 (100.0) | 14 (73.7) | 20 (83.3) |
| Hispanic | 0 (0.0) | 5 (26.3) | 4 (16.7) |
| Education |  |  |  |
| High School/Equivalent | 0 (0.0) | 3 (15.8) | 4 (16.7) |
| College | 2 (33.3) | 8 (42.1) | 10 (41.7) |
| Post Graduate | 4 (66.7) | 7 (36.8) | 8 (33.3) |
| Other | 0 (0.0) | 1 (5.3) | 2 (8.3) |
| Body mass index, kg/m<sup>2</sup> | 25.9 (2.4) | 25.9 (2.9) | 26.9 (4.1) |
| Glucose, mg/dL |  |  |  |
| Mean (SD) | 99.8 (8.1) | 96.6 (8.3) | 99.2 (5.7) |
| Median (IQR) | 98.0 (96.3, 102.0) | 94.0 (91.0, 102.5) | 99.5 (94.8, 103.0) |
| Lactate, mmol/L |  |  |  |
| Mean (SD) | 1.0 (0.4) | 1.1 (0.4) | 1.3 (0.8) |
| Median (IQR) | 0.9 (0.7, 1.2) | 1.0 (0.9, 1.2) | 1.1 (0.9, 1.4) |
| Ketones, umol/L |  |  |  |
| Mean (SD) | 205.3 (111.0) | 144.7 (157.9) | 124.6 (79.2) |
| Median (IQR) | 211.9 (133.0, 275.3) | 84.9 (52.6, 159.6) | 96.6 (67.8, 180.1) |
| NEFA, mmol/L |  |  |  |
| Mean (SD) | 0.6 (0.1) | 0.5 (0.2) | 0.5 (0.1) |
| Median (IQR) | 0.6 (0.5, 0.7) | 0.4 (0.4, 0.7) | 0.5 (0.4, 0.6) |
| Glycerol, mg/dL |  |  |  |
| Mean (SD) | 0.5 (0.3) | 0.5 (0.2) | 0.4 (0.1) |
| Median (IQR) | 0.4 (0.3, 0.6) | 0.4 (0.4, 0.6) | 0.4 (0.3, 0.5) |
| Insulin, pg/mL |  |  |  |
| Mean (SD) | 275.5 (92.4) | 264.8 (121.5) | 308.5 (138.2) |
| Median (IQR) | 289.5 (203.5, 323.8) | 217.0 (188.0, 337.5) | 260.0 (207.5, 361.0) |
| Glucagon, pM |  |  |  |
| Mean (SD) | 9.4 (3.3) | 11.7 (4.8) | 21.5 (38.3) |
| Median (IQR) | 8.3 (6.9, 10.6) | 11.6 (8.3, 14.2) | 13.3 (11.6, 16.5) |
| Cortisol, ug/dL |  |  |  |
| Mean (SD) | 13.7 (4.5) | 13.3 (5.4) | 12.6 (2.7) |
| Median (IQR) | 14.5 (13.2, 15.4) | 12.6 (11.0, 17.1) | 12.4 (11.0, 14.1) |
| Creatine Kinase, IU/L |  |  |  |
| Mean (SD) | 159.2 (58.6) | 167.2 (80.8) | 407.8 (561.2) |
| Median (IQR) | 180.5 (130.3, 192.5) | 153.0 (105.0, 211.5) | 176.5 (131.3, 442.3) |

Participants in the control group did not participate in familiarization sessions. Table values are mean (SD) for continuous variables (unless noted otherwise) and N (column percent) for categorical variables. IQR, interquartile range; NEFA, non-esterified fatty acids; SD, standard deviation

**Table S3.** Median (25^th^, 75^th^ percentile) number of familiarization sessions completed and number of days between sessions and the baseline acute test.

| **Familiarization sessions** | **Endurance, N = 65** | **Resistance, N = 73** |
|---|---|---|
| Number of sessions completed | 2 (2, 2) | 3 (3, 3) |
| Days between sessions 1 and 2 | 2 (2, 3) | 3 (2, 4) |
| Days between sessions 2 and 3 | --- | 2 (2, 3) |
| Days between first session and baseline acute test | 9 (7, 10) | 11 (10, 13) |
| Days between last session and baseline acute test | 6 (5, 7) | 6 (5, 7) |

